# Session time of day and upper-extremity response to transcutaneous spinal stimulation in persons with chronic cervical spinal cord injury: a post hoc analysis of the Up-LIFT trial

**DOI:** 10.64898/2026.12.06.26369671

**Authors:** Naama Nijk, Kristen Gelenitis, Jonathan Stefanov, Guogen Shan, Randy D. Trumbower

## Abstract

**Introduction:** Transcutaneous spinal stimulation (ARC^EX^ Therapy) improves upper-extremity strength after chronic cervical spinal cord injury (SCI), but responses vary, and clinicians lack modifiable predictors. Building on preclinical evidence linking daily variation in adenosine-mediated inhibition to neuroplasticity, we tested whether the time of day of ARC^EX^ sessions relates to upper-extremity strength and functional gains.

**Methods:** In this post hoc analysis of the Up-LIFT trial, 60 participants completed 2 months of rehabilitation alone, then 2 months with ARC^EX^ Therapy. We classified participants as Early (n=25) or Late (n=27) when ≥70% of their session midpoints fell before or after the cohort median (12:54) and related each participant’s mean session time to changes in 8 outcomes (n=56). The rehabilitation-alone phase served as a comparison.

**Results:** All 8 standardized between-group estimates favored Early; 5 were small. Grasp force (Hedges’ *g=−0.74*; 95% CI, −1.30 to −0.26) and pinch force (*g=−0.68*; 95% CI, −1.22 to −0.18) showed the largest differences, with median between-group differences of 13.1 N and 9.2 N, more than twice their minimally important differences. Both survived Holm correction of one-sided tests, but not every sensitivity analysis. Responder rates favored Early (any response, 96.0% vs 81.5%). Continuous associations were directionally similar but nonsignificant. During rehabilitation alone, grasp and pinch force showed no Early advantage; the phase-by-timing interaction did not reach significance.

**Conclusions:** Earlier ARC^EX^ sessions were associated with greater hand-force gains, a pattern we did not observe with rehabilitation alone. Trials should record session timing, and randomized studies should test whether scheduling affects response.

**Parent Trial Registration:** ClinicalTrials.gov NCT04697472 (https://clinicaltrials.gov/study/NCT04697472)

## Introduction

Restoring arm and hand function is a top priority for people with cervical spinal cord injury (SCI).^1^ Transcutaneous spinal stimulation delivered during task-specific upper-extremity training aims to engage residual sensorimotor networks that training alone cannot fully recruit. In the Up-LIFT pivotal trial, 60 participants completed at least 24 sessions of rehabilitation alone followed by at least 24 sessions of rehabilitation combined with ARC^EX^ Therapy; 72% achieved minimally important improvement in both strength and functional domains, and 90% improved in at least one domain.^2^ These results supported U.S. Food and Drug Administration (FDA) De Novo authorization of ARC^EX^ Therapy for improving hand strength and sensation after chronic incomplete cervical SCI.^3^ The system delivers electrical stimulation through surface electrodes over the cervical spine, with parameters and electrode placement individualized to each participant.^4^ Despite this overall benefit, individual responses varied, as they do across stimulation-based therapies in SCI.^5,6^ As ARC^EX^ Therapy enters clinical practice, identifying modifiable factors that shape response becomes a practical priority.

Time of day may influence how individuals respond to neuromodulation, yet rehabilitation research rarely treats it as a variable. Staffing, transportation, and participant availability usually set rehabilitation schedules, and trials rarely standardize or report clock time, time since waking, sleep, caffeine intake, or medication timing. Yet circadian and sleep-wake processes alter cortical excitability, inhibition, synaptic efficacy, and plasticity.^7,8^ Noninvasive brain stimulation studies show that timing matters, but not in a single direction. Paired associative stimulation induces greater motor-cortical plasticity later in the day, partly in relation to lower cortisol.^9^ Recent work in transcranial direct current stimulation similarly proposes a “circadian-homeostatic window of efficacy” shaped by chronotype, prior sleep, wake time, and the excitatory-inhibitory state of the targeted circuit, focusing on the balance between glutamatergic drive and GABAergic inhibition.^10^ This framework holds that timing matters but does not predict the direction for spinal neuromodulation, which likely depends on which time-varying process limits the neuroplastic mechanism of a given intervention.^10^

For activity-dependent spinal plasticity, adenosine is a strong candidate for that limiting process. Extracellular adenosine rises with neural activity and accumulates across wakefulness, suppressing excitability and synaptic transmission.^11,12^ This homeostatic brake protects against excessive activation, but it may also constrain the repeated neural activity on which stimulation-enabled training depends (**Figure 1A**). Preclinical work supports the relevance of this pathway. Time-of-day-related elevation in adenosine levels increases inhibitory tone and limits synaptic transmission^13^ and can alter the mechanism and, depending on the protocol, the magnitude of intermittent-hypoxia-induced motor plasticity.^14^ Moreover, adenosine receptor antagonism can release this brake, strengthening chemically and electrically evoked locomotor networks^15^ and enhancing plasticity induced by epidural spinal stimulation^16^ and intermittent hypoxia.^17^ Adenosine is unlikely to be the only contributor, but caffeine, a widely used non-selective adenosine receptor antagonist, makes it particularly actionable.^18,19^

**Figure 1.**
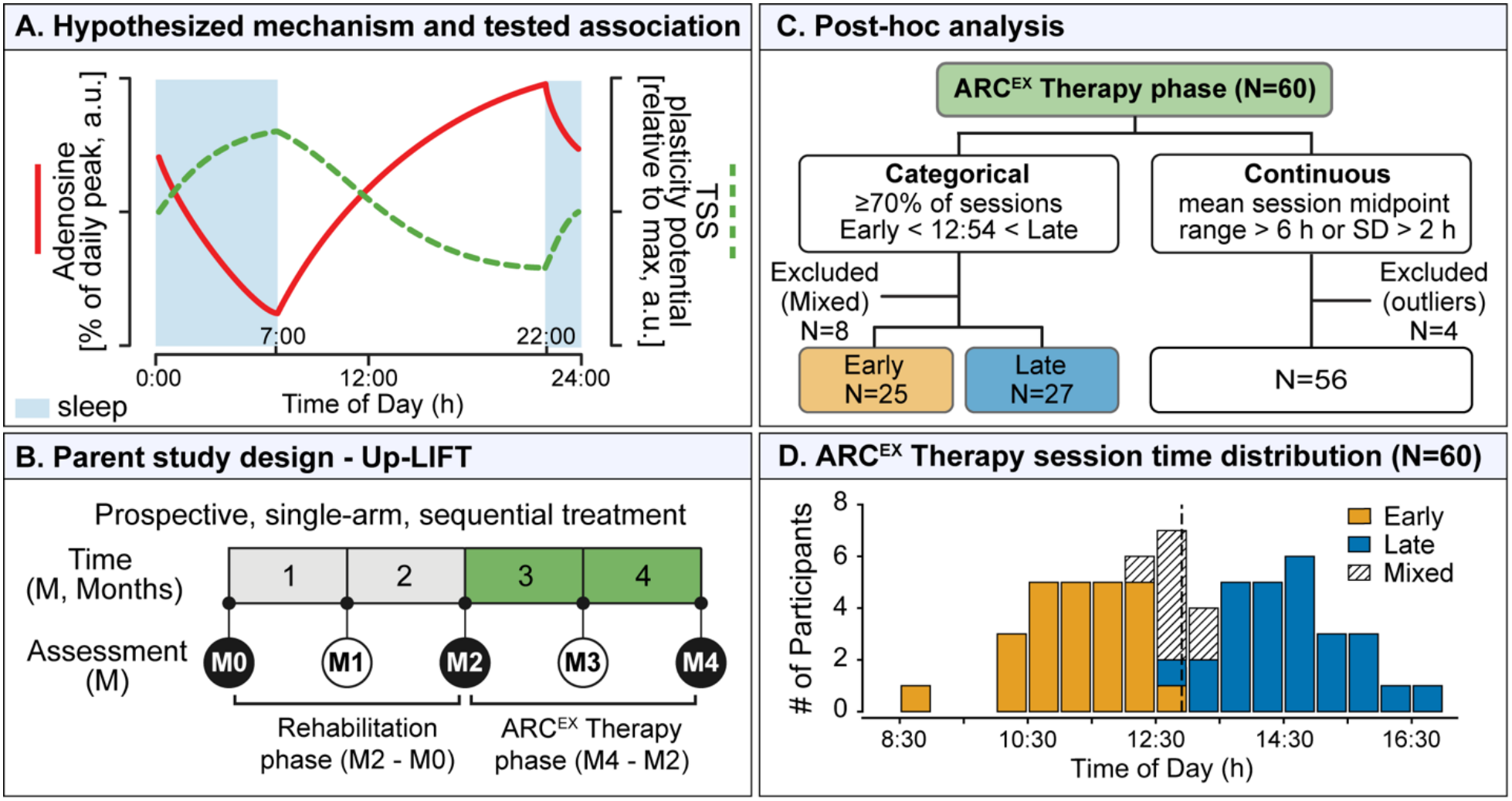
Study rationale, parent trial design, and timing analyses. (**A**) Conceptual time-of-day model. Adenosine accumulates across wakefulness, increasing adenosine A₁ receptor–mediated neural inhibition. The potential for transcutaneous spinal stimulation (TSS)-enabled plasticity is hypothesized to decrease as adenosine-mediated inhibition increases. Curves are conceptual and do not represent measured data. Shading indicates an approximate sleep period from 22:00 to 07:00. (**B**) Up-LIFT was a prospective, single-arm, sequential-treatment study comprising 2 months of rehabilitation alone (M2−M0), followed by 2 months of rehabilitation with ARC^EX^ Therapy (M4−M2); assessments occurred from M0 through M4. (**C**) Post hoc timing analyses of the ARC^EX^ Therapy phase included all 60 completers. For the categorical analysis, Early (n=25) and Late (n=27) required ≥70% of session midpoints before or after the cohort median of 12:54, respectively; eight participants were classified as Mixed-schedule and excluded. The continuous analysis used each participant’s mean session midpoint and included 56 participants after excluding four with a session-midpoint range ≥6 hours or SD ≥2 hours. (**D**) Distribution of participants’ mean ARC^EX^ Therapy session midpoints, colored by categorical timing group. The dashed vertical line marks 12:54. M, study month; SD, standard deviation; TSS, transcutaneous spinal stimulation.

Up-LIFT offers a clinically relevant opportunity to test this prediction. Because spinal adenosine cannot be measured during clinical rehabilitation, we used session clock time as an indirect, accessible proxy for accumulated wakefulness (**Figure 1B-D**). We hypothesized that earlier ARC^EX^ Therapy sessions would be associated with greater upper-extremity improvement. Because every participant completed a rehabilitation-alone phase before stimulation, we also examined whether timing-related patterns differed between the rehabilitation-alone and ARC^EX^ Therapy phases.

## Methods

### Up-LIFT participants and ARC^EX^ Therapy

We conducted a post hoc analysis of the Up-LIFT trial (ClinicalTrials.gov NCT04697472), a prospective, single-arm, open-label, sequential-treatment study conducted at 14 sites.2 The parent protocol did not include this timing analysis. We formulated the directional hypothesis before we received outcome data; we did not register a separate analysis plan. We report this analysis following the STROBE guidelines for observational studies.^20^ The parent trial enrolled 65 participants, and the 60 who completed the protocol formed the analysis population. These completers represented 13 sites; the remaining site enrolled one participant who withdrew early. The parent trial enrolled adults aged 22 –75 years with chronic (>12 months), non-progressive cervical SCI at C2–C8, American Spinal Injury Association Impairment Scale (AIS) grade B, C, or D, and enough residual upper-extremity function to train.

Participants completed 2 months of structured rehabilitation alone (baseline to month 2), followed by 2 months of the same rehabilitation combined with ARC^EX^ Therapy (month 2 to month 4; **Figure 1B**). The protocol required at least 24 sessions per phase (mean completed, 25 per phase), each lasting 60 minutes. During the ARC^EX^ phase, an investigational cervical transcutaneous stimulator (ONWARD Medical, Lausanne, Switzerland) delivered stimulation during the full 60-minute session with a 10-kHz carrier and typically 30-Hz bursts of ten 100-µs pulses.^2,4^ Therapists individualized electrode placement and amplitude according to motor thresholds, comfort, and the trained task.4 Sites scheduled sessions based on clinic and participant availability; the protocol did not specify the time of day.

The Advarra Institutional Review Board (Pro00046320) and each site’s institutional review board or ethics committee approved the parent trial (sponsor protocol DOC1622), which followed the Declaration of Helsinki and Good Clinical Practice; all participants provided written informed consent.^2^ For this secondary analysis of de-identified trial data, the Mass General Brigham Institutional Review Board determined that the project qualified for exemption (2026P003098).

### Treatment-timing exposure

We derived treatment timing from therapist session records, which logged each session’s start time in local site time. The investigational ARC^EX^ devices did not record stimulation timing. We defined each session’s midpoint as the start time plus 30 minutes, assuming a 60-minute session, and characterized each participant’s ARC^EX^-phase schedule using the mean, standard deviation (SD), and range of session midpoints. We confirmed that all completers attended at least 24 sessions per phase. However, 19 therapy records lacked timestamps, resulting in 1 to 11 missing session-time entries across five participants. We based timing summaries and session classifications on available records; we did not impute sessions with missing timestamps.

### Analysis cohorts

#### Phase terminology

We refer to the rehabilitation-alone phase as the Rehab phase and the rehabilitation with ARC^EX^ Therapy phase as the ARC^EX^ phase.

#### ARC^EX^ phase categorical analysis

We classified the 60 trial completers based on the proportion of their ARC^EX^ Therapy session midpoints that fell before or after the median of participant mean midpoints (12:54). We defined participants as Early when ≥70% of their session midpoints fell before the cutoff, Late when ≥70% fell at or after it, and Mixed-schedule otherwise. This yielded 25 Early, 27 Late, and 8 Mixed-schedule participants. We selected the 70% threshold before analyzing outcomes, balancing schedule separation against group size (**Figure 2A**). After fixing the primary threshold, we assessed robustness by repeating the Early–Late comparisons at thresholds from 60% to 90% in 5-percentage-point increments (see Sensitivity analyses). Mixed-schedule participants contributed to descriptive summaries but not to Early–Late comparisons.

**Figure 2.**
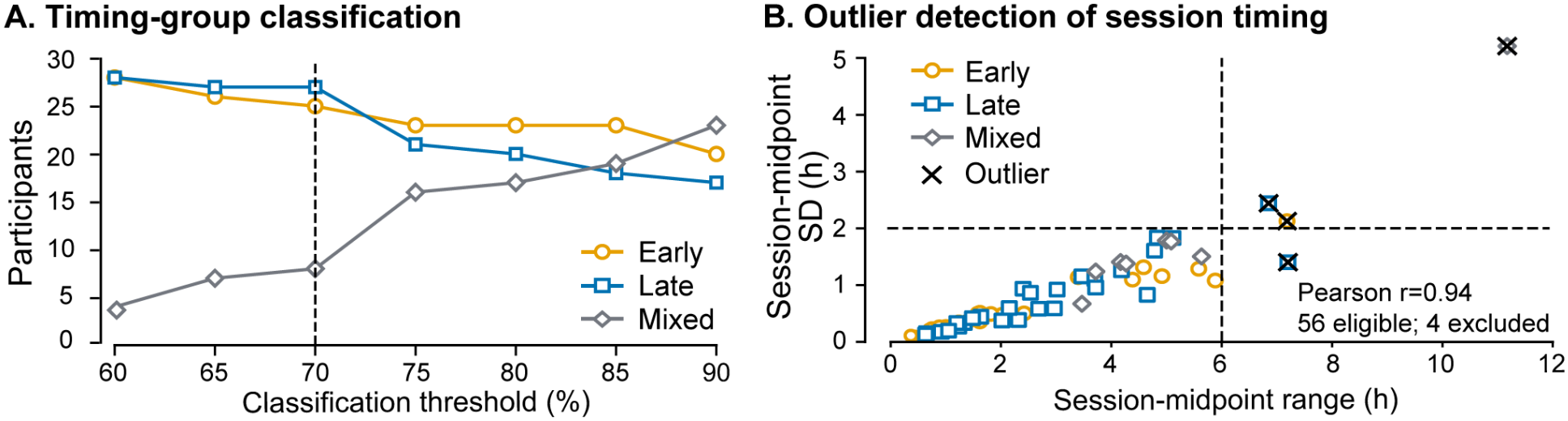
Sensitivity of timing classification and identification of irregular schedules. (**A**) Numbers of participants classified as Early, Late, or Mixed when the required proportion of sessions before or after the 12:54 cutoff was varied from 60% to 90%. The dashed vertical line marks the selected 70% threshold, which classified 25 participants as Early, 27 as Late, and eight as Mixed. (**B**) Relationship between each participant’s session-midpoint range and SD. Dashed lines show the continuous-analysis exclusion criteria of range ≥6 hours or SD ≥2 hours. Crosses identify the four excluded participants; 56 remained eligible. Symbol color and shape indicate the categorical timing group. The Pearson correlation between session-midpoint range and SD was 0.94. SD, standard deviation.

#### ARC^EX^ phase continuous analysis

We summarized each participant’s ARC^EX^-phase timing using their mean session midpoint. Because a single mean time may poorly represent a highly variable schedule, we restricted the continuous analyses to participants with a session-midpoint range <6 h and SD <2 h. We selected these limits from the distribution of within-participant variability (**Figure 2B**), before examining outcomes. Four participants exceeded at least one limit, leaving 56 for continuous analyses, which used each participant’s mean session midpoint directly.

#### Rehab phase

We classified timing separately for the 60 participants during the rehabilitation-alone phase (baseline to month 2) using the same criteria and that phase’s own median midpoint (12:23). This yielded 26 Early, 25 Late, and 9 Mixed-schedule participants for categorical analyses and 54 participants for continuous analyses.

### Outcomes and responder definitions

Trained assessors who were not blinded to treatment timing evaluated upper-extremity outcomes without stimulation at baseline (BL; M0) and monthly through month 4 (M1, M2, M3, M4). We analyzed baseline, month 2, and month 4 because they bound the Rehab and ARC^EX^ phases. The trial did not record assessment clock times.

Outcomes included pinch force and grasp force (newtons),^21^ measured with Commander Echo Console Dynamometers (JTech Medical, Salt Lake City, UT); the International Standards for Neurological Classification of Spinal Cord Injury Upper Extremity Motor Score (UEMS) and Upper-Extremity Sensory Score (UESS);^22^ the Capabilities of Upper Extremity Test (CUE-T);^23^ and the Graded Redefined Assessment of Strength, Sensibility and Prehension (GRASSP) Strength, Prehension Performance, and Sensibility scores.^24^ Higher values indicate better performance for all measures.

Responder definitions followed the minimally important difference (MID) thresholds used in the parent Up-LIFT trial:^2^ ≥2 UEMS points, ≥4 GRASSP Strength points, ≥2.4 N of pinch force, ≥6 N of grasp force, ≥4 CUE-T points, or ≥2 GRASSP Prehension Performance points. A strength responder met the MID for at least one strength outcome: UEMS, GRASSP Strength, pinch force, or grasp force. A function responder met the MID for either CUE-T or GRASSP Prehension Performance. Overall response required both a strength and a function response, whereas any response required either type.

The parent trial did not define MIDs for UESS or GRASSP Sensibility, so we included these measures in outcome analyses but not in responder classifications. The primary interval was month 2 to month 4 (ARC^EX^ phase). Baseline to month 2 (Rehab phase) served as the comparison condition. We applied the same thresholds descriptively to rehabilitation-alone changes. For each outcome, analyses included participants with both assessments required to calculate change; we did not impute missing values.

### Statistical analysis

#### Cohort characteristics

We summarized age, sex, time since injury, neurological level of injury, AIS grade, ethnicity, and race for the full cohort and each ARC^EX^ timing group. Exploratory Early–Late comparisons used two-sided Welch t tests for age, time since injury, and recorded timed-session counts; Fisher exact tests for binary characteristics; and Fisher–Freeman–Halton exact tests for multicategory characteristics. We compared participant timing summaries using two-sided Mann–Whitney U tests. Table 1 *p* values are unadjusted descriptive comparisons and did not determine which covariates entered the demographic sensitivity analysis.

**Table 1.** ARC^EX^ grouping characteristics, demographics, and recorded treatment exposure.

| ***A. ARC<sup>EX</sup> phase grouping characteristics*** |  |  |  |  |  |
| **Characteristic** | **Full cohort<br>(n=60)** | **Early<br>(n=25)** | **Late<br>(n=27)** | **Mixed-schedule<br>(n=8)** | **Early–Late p value** |
|---|---|---|---|---|---|
| **Participants** | 60 | 25 | 27 | 8 | — |
| **Participant mean session midpoint, median [IQR]** | 12:54 [11:49, 14:21] | 11:25 [10:51, 11:55] | 14:34 [13:53, 15:11] | 12:54 [12:48, 12:57] | <.001 |
| **Within-participant timing SD (h)** | 0.59 [0.33, 1.25] | 0.36 [0.26, 1.08] | 0.60 [0.35, 1.13] | 1.46 [1.35, 1.77] | .148 |
| **Within-participant timing range (h)** | 2.41 [1.23, 4.43] | 1.58 [1.00, 3.40] | 2.53 [1.41, 3.95] | 4.63 [4.05, 5.22] | .122 |
| **Sessions before phase cutoff (%)** | 48.0 [4.0, 97.2] | 100.0 [91.7, 100.0] | 0.0 [0.0, 20.6] | 55.2 [43.4, 62.5] | — |
| **Eligible for categorical comparison** | 52/60 (86.7%) | 25/25 (100.0%) | 27/27 (100.0%) | 0/8 (0.0%) | — |
| **Eligible for continuous analysis** | 56/60 (93.3%) | 24/25 (96.0%) | 25/27 (92.6%) | 7/8 (87.5%) | — |
| ***B. ARC<sup>EX</sup> phase demographic and injury characteristics*** |  |  |  |  |  |
| **Characteristic** | **Full cohort<br>(n=60)** | **Early<br>(n=25)** | **Late<br>(n=27)** | **Mixed-schedule<br>(n=8)** | **Early–Late p value** |
| **Male** | 50 (83.3%) | 19 (76.0%) | 23 (85.2%) | 8 (100.0%) | .492 |
| **Female** | 10 (16.7%) | 6 (24.0%) | 4 (14.8%) | 0 (0.0%) | — |
| **Age (years), mean (SD)** | 47.2 (15.5) | 43.8 (14.8) | 48.2 (17.0) | 54.5 (10.0) | .317 |
| **Time since injury (years), mean (SD)** | 6.1 (7.5) | 6.4 (8.9) | 4.8 (4.7) | 9.5 (10.1) | .431 |
| **AIS grade B** | 9 (15.0%) | 5 (20.0%) | 4 (14.8%) | 0 (0.0%) | .709 |
| **AIS grade C** | 28 (46.7%) | 10 (40.0%) | 14 (51.9%) | 4 (50.0%) | — |
| **AIS grade D** | 23 (38.3%) | 10 (40.0%) | 9 (33.3%) | 4 (50.0%) | — |
| **Neurological level C2** | 8 (13.3%) | 3 (12.0%) | 3 (11.1%) | 2 (25.0%) | .480 |
| **Neurological level C3** | 3 (5.0%) | 2 (8.0%) | 1 (3.7%) | 0 (0.0%) | — |
| **Neurological level C4** | 16 (26.7%) | 8 (32.0%) | 7 (25.9%) | 1 (12.5%) | — |
| **Neurological level C5** | 13 (21.7%) | 3 (12.0%) | 8 (29.6%) | 2 (25.0%) | — |
| **Neurological level C6** | 13 (21.7%) | 5 (20.0%) | 7 (25.9%) | 1 (12.5%) | — |
| **Neurological level C7** | 6 (10.0%) | 4 (16.0%) | 1 (3.7%) | 1 (12.5%) | — |
| **Neurological level Not recorded** | 1 (1.7%) | 0 (0.0%) | 0 (0.0%) | 1 (12.5%) | — |
| **Ethnicity Non-Hispanic or Latino** | 57 (95.0%) | 22 (88.0%) | 27 (100.0%) | 8 (100.0%) | .104 |
| **Ethnicity Hispanic or Latino** | 3 (5.0%) | 3 (12.0%) | 0 (0.0%) | 0 (0.0%) | — |
| **Race White** | 54 (90.0%) | 24 (96.0%) | 25 (92.6%) | 5 (62.5%) | 1.000 |
| **Race Asian** | 3 (5.0%) | 0 (0.0%) | 1 (3.7%) | 2 (25.0%) | — |
| **Race Black or African American** | 1 (1.7%) | 1 (4.0%) | 0 (0.0%) | 0 (0.0%) | — |
| **Race Asian and White** | 1 (1.7%) | 0 (0.0%) | 1 (3.7%) | 0 (0.0%) | — |
| **Race Other** | 1 (1.7%) | 0 (0.0%) | 0 (0.0%) | 1 (12.5%) | — |
| ***C. ARC<sup>EX</sup> phase recorded treatment exposure*** |  |  |  |  |  |
| **Characteristic** | **Full cohort<br>(n=60)** | **Early<br>(n=25)** | **Late<br>(n=27)** | **Mixed-schedule<br>(n=8)** | **Early–Late p value** |
| **Recorded timed sessions total** | 1484 | 625 | 665 | 194 | — |
| **Recorded timed sessions per participant mean (SD)** | 24.7 (2.3) | 25.0 (1.5) | 24.6 (3.1) | 24.2 (0.5) | .583 |
| **Recorded timed sessions per participant range** | 13–29 | 23–28 | 13–29 | 24–25 | — |
| **Participants with fewer than 24 timed records** | 5 (8.3%) | 2 (8.0%) | 3 (11.1%) | 0 (0.0%) | 1.000 |

Timing variables are presented as median [IQR]; age, time since injury, and recorded session counts as mean (SD); and categorical characteristics as n (%). Early and Late classifications required ≥70% of recorded session midpoints before 12:54:25.4 and at or after 12:54:25.4, respectively. Mixed-schedule participants are described in this table but were excluded from Early–Late categorical timing analyses; those meeting the timing-stability criteria were included in continuous analyses. *P* values compare Early and Late only: two-sided Welch *t* tests for age, time since injury, and session counts; Mann–Whitney *U* tests for timing summaries; Fisher exact tests for binary characteristics; and Fisher–Freeman–Halton exact tests for multicategory characteristics. All tests are two-sided, with unadjusted exploratory *p* values; one overall *p* value is shown per categorical variable, and dashes indicate that no separate test was performed. One neurological-level value was missing in the Mixed-schedule group; percentages retain the full group denominator. All completers performed at least 24 sessions per phase; fewer timed records reflect missing therapy-log entries rather than missed treatment sessions. Session times were obtained from therapy notes.

#### Hypothesis testing

Based on evidence linking wakefulness-related adenosinergic inhibition to neuroplasticity,^14^ we hypothesized that earlier ARC^EX^ sessions would be associated with greater improvement. We therefore prespecified the directional hypothesis and used one-sided tests for the ARC^EX^ categorical and continuous analyses. We treat the categorical Early–Late comparison as the primary analysis and the continuous analysis as secondary. We controlled for multiple comparisons using the Holm–Bonferroni procedure,^25^ applying it separately across the eight outcomes in each analysis family, with α=.05. We report nominal and Holm-adjusted p values and base significance on the adjusted values. Supplementary Table S3 reports two-sided p values for the categorical and continuous analyses. Because we did not register this analysis, we treat effect estimates and their two-sided 95% confidence intervals as the primary evidence and p-values as supporting evidence. The parent trial fixed the sample, so we did not perform an a priori power calculation; with 25 Early and 27 Late participants, the categorical comparison had 80% power to detect a standardized difference of approximately 0.69 (one-sided α=.05, before multiplicity correction).

#### Estimation

We calculated two-sided 95% percentile confidence intervals for standardized effects, Hodges–Lehmann estimates of between-group differences in change, and Spearman correlations using 10,000 participant-level bootstrap resamples. Resampling preserved each participant’s paired observations; for Early–Late comparisons, we resampled participants independently within each group, preserving group sizes. We report pointwise confidence intervals without adjustment for multiple comparisons. We performed data analyses in MATLAB R2023a (MathWorks, Natick, MA, USA).

#### Responder analyses

For each phase, we summarized responder proportions and the distribution of nonresponders across the Early and Late groups. In the ARC^EX^ phase, exploratory one-sided Fisher exact tests assessed whether responder proportions were higher in Early than Late, with Holm–Bonferroni correction across the four responder definitions. We summarized Rehab-phase responder proportions descriptively.

#### Categorical outcome analyses

We calculated change as M4−M2 for the ARC^EX^ phase and M2−BL for the Rehab phase, using timing groups defined independently within each phase. Within each timing group, we standardized mean change by the square root of the average pre– and post-phase variances (g_within_); positive values indicate improvement. Between timing groups, we standardized the Late-minus-Early difference in mean change by the pooled SD of individual change (g_between_); negative values favor Early. Because the two estimates use different standardizers, their magnitudes are not directly comparable. We applied Hedges’ small-sample correction to both estimates. We compared change scores using one-sided Mann–Whitney tests of greater improvement in Early during the ARC^EX^ phase and two-sided Mann–Whitney tests during the Rehab phase. We applied Holm–Bonferroni correction separately across the eight outcomes within each phase. For the ARC^EX^ phase, we also report Hodges–Lehmann estimates in native units, calculated as the median of all pairwise Late-minus-Early differences in change.

#### Continuous timing analyses

For each phase, we related each participant’s mean session midpoint to outcome change using Spearman rank correlations; negative coefficients indicate less improvement with later sessions. ARC^EX^-phase analyses used one-sided p values to test the directional hypothesis that earlier treatment was associated with greater improvement (ρ<0), whereas Rehab-phase analyses used two-sided p values. We report two-sided 95% CIs and applied Holm–Bonferroni correction separately across the eight outcomes within each phase.

#### Sensitivity analyses

Because the parent trial did not randomize timing, confounders could differ between timing groups. We therefore tested the robustness of the timing associations in six sensitivity analyses and applied the Holm–Bonferroni correction across the eight outcomes within each analysis family. Tests of the directional hypothesis (greater improvement in Early) were one-sided; all other tests were two-sided. First, we adjusted the Early–Late comparisons for age, sex, time since injury, neurological level of injury, and AIS grade, separately and together. Second, we adjusted for phase-starting M2 values using ANCOVA and examined whether rehabilitation-alone improvement (M2−BL) predicted subsequent ARC^EX^ improvement (M4−M2). Third, we described timing-group composition by site and assessed site effects with site-stratified van Elteren tests and leave-one-site-out analyses. Fourth, we used mixed models to test whether the Early–Late contrast differed between rehabilitation alone and ARC^EX^ Therapy. Fifth, we repeated the categorical comparisons at classification thresholds from 60% to 90% and compared recorded timed-session counts between groups. Finally, we repeated the primary categorical comparisons after excluding outcome-specific changes outside the pooled Early–Late outer fences (Q₁ − 3×IQR and Q₃ + 3×IQR). The Supplementary Methods provide full details.

## Results

### Early and Late groups had similar session counts and cohort characteristics

The phase timing dataset contained 1,484 recorded sessions with timestamps across the 60 trial completers, with a mean of 24.7 sessions per participant (SD, 2.3; range, 13–29). The median participant mean midpoint was 11:25 (IQR, 10:51–11:55) in Early and 14:34 (IQR, 13:53–15:11) in Late, a separation of approximately 3 hours. The groups had similar numbers of ARC^EX^ Therapy sessions with recorded times (25.0 vs 24.6; p=.583). Outcome-specific samples for the Early–Late comparisons ranged from 50 to 52 participants (**Table 2; Supplementary Table S1**).

**Table 2.** Categorical and continuous timing analyses by treatment phase.

| ***A. Categorical analysis: Within-group Δ*** |  |  |  |  |  |
| **Rehab phase** |  |  |  |  |  |
| **Outcome** | **n E/L** | **Early change mean (SD)** | **Late change mean (SD)** | **Early g<sub>within</sub> [95% CI]** | **Late g<sub>within</sub> [95% CI]** |
|---|---|---|---|---|---|
| **Grasp force** | 26/25 | 4.4 (28.8) | 10.7 (27.8) | 0.04 [−0.06, 0.19] | 0.07 [<0.01, 0.18] |
| **Pinch force** | 25/23 | 2.1 (16.2) | 2.2 (16.3) | 0.05 [−0.08, 0.21] | 0.03 [−0.05, 0.12] |
| **GRASSP Strength** | 26/25 | 4.7 (7.0) | 2.2 (5.1) | 0.29 [0.14, 0.47] | 0.11 [0.02, 0.22] |
| **CUE-T** | 26/25 | 4.1 (6.0) | 6.0 (6.6) | 0.18 [0.08, 0.33] | 0.22 [0.12, 0.35] |
| **UEMS** | 26/25 | 0.8 (2.5) | −0.4 (3.2) | 0.08 [−0.01, 0.20] | −0.04 [−0.18, 0.08] |
| **GRASSP Prehension Performance** | 26/25 | 0.2 (3.4) | 1.9 (3.7) | 0.03 [−0.15, 0.22] | 0.18 [0.03, 0.35] |
| **UESS** | 26/25 | 0.5 (6.1) | −1.2 (5.5) | 0.07 [−0.21, 0.37] | −0.13 [−0.35, 0.09] |
| **GRASSP Sensibility** | 26/25 | 0.1 (1.0) | 0.1 (2.4) | 0.02 [−0.06, 0.12] | 0.02 [−0.16, 0.20] |
| **ARC<sup>EX</sup> phase** |  |  |  |  |  |
| **Outcome** | **n E/L** | **Early change mean (SD)** | **Late change mean (SD)** | **Early *g*<sub>within</sub> [95% CI]** | **Late *g*<sub>within</sub> [95% CI]** |
| **Grasp force** | 25/27 | 21.3 (27.9) | 3.4 (19.1) | 0.20 [0.13, 0.34] | 0.02 [−0.02, 0.08] |
| **Pinch force** | 25/25 | 11.2 (13.7) | 0.2 (17.7) | 0.21 [0.12, 0.35] | <0.01 [−0.09, 0.10] |
| **GRASSP Strength** | 25/26 | 4.6 (6.3) | 1.4 (4.3) | 0.26 [0.13, 0.45] | 0.07 [−0.02, 0.16] |
| **CUE-T** | 25/27 | 6.0 (6.0) | 4.5 (5.0) | 0.29 [0.20, 0.43] | 0.16 [0.09, 0.27] |
| **UEMS** | 25/27 | 2.6 (3.6) | 1.9 (2.9) | 0.30 [0.16, 0.52] | 0.19 [0.08, 0.35] |
| **GRASSP Prehension Performance** | 25/27 | 1.5 (3.5) | 1.1 (2.1) | 0.20 [0.03, 0.38] | 0.11 [0.03, 0.23] |
| **UESS** | 25/27 | 3.0 (4.9) | 2.5 (5.0) | 0.36 [0.14, 0.68] | 0.25 [0.09, 0.47] |
| **GRASSP Sensibility** | 25/27 | 0.8 (2.1) | 0.6 (2.7) | 0.20 [0.01, 0.40] | 0.10 [−0.06, 0.34] |
| ***B. Categorical analysis: Between-group Δ*** |  |  |  |  |  |
| **Rehab phase** |  |  |  |  |  |
| **Outcome** | **g<sub>between</sub> [95% CI]** | **Nominal p** | **Holm p** |  |  |
| **Grasp force** | 0.22 [−0.33, 0.78] | .445 | 1.000 |  |  |
| **Pinch force** | <0.01 [−0.53, 0.64] | .780 | 1.000 |  |  |
| **GRASSP Strength** | −0.41 [−0.94, 0.10] | .156 | 1.000 |  |  |
| **CUE-T** | 0.29 [−0.27, 0.83] | .497 | 1.000 |  |  |
| **UEMS** | −0.42 [−0.91, 0.11] | .438 | 1.000 |  |  |
| **GRASSP Prehension Performance** | 0.47 [−0.06, 1.17] | .043 | .348 |  |  |
| **UESS** | −0.30 [−0.85, 0.25] | .532 | 1.000 |  |  |
| **GRASSP Sensibility** | 0.02 [−0.43, 0.78] | .357 | 1.000 |  |  |
| **ARC<sup>EX</sup> phase** |  |  |  |  |  |
| **Outcome** | ***g*<sub>between</sub> [95% CI]** | **Nominal p** | **Holm p** |  |  |
| **Grasp force** | −0.74 [−1.30, −0.26] | .004 | **.029** |  |  |
| **Pinch force** | −0.68 [−1.22, −0.18] | .007 | **.049** |  |  |
| **GRASSP Strength** | −0.57 [−1.07, −0.07] | .027 | .164 |  |  |
| **CUE-T** | −0.26 [−0.81, 0.27] | .194 | .971 |  |  |
| **UEMS** | −0.24 [−0.75, 0.34] | .206 | .971 |  |  |
| **GRASSP Prehension Performance** | −0.13 [−0.70, 0.43] | .430 | .971 |  |  |
| **UESS** | −0.10 [−0.68, 0.42] | .254 | .971 |  |  |
| **GRASSP Sensibility** | −0.08 [−0.63, 0.48] | .568 | .971 |  |  |
| ***C. Continuous analysis*** |  |  |  |  |  |
| **Rehab phase** |  |  |  |  |  |
| **Outcome** | **n** | **Spearman ρ [95% CI]** | **Nominal p** | **Holm p** |  |
| **Grasp force** | 54 | 0.13 [−0.14, 0.39] | .337 | 1.000 |  |
| **Pinch force** | 50 | 0.18 [−0.07, 0.42] | .215 | 1.000 |  |
| **GRASSP Strength** | 53 | −0.26 [−0.50, <0.01] | .058 | .406 |  |
| **CUE-T** | 54 | 0.11 [−0.16, 0.38] | .409 | 1.000 |  |
| **UEMS** | 54 | −0.08 [−0.34, 0.18] | .552 | 1.000 |  |
| **GRASSP Prehension Performance** | 54 | 0.33 [0.09, 0.54] | .016 | .127 |  |
| **UESS** | 54 | −0.09 [−0.34, 0.17] | .504 | 1.000 |  |
| **GRASSP Sensibility** | 54 | −0.02 [−0.29, 0.25] | .882 | 1.000 |  |
| **ARC<sup>EX</sup> phase** |  |  |  |  |  |
| **Outcome** | **n** | **Spearman ρ [95% CI]** | **Nominal p** | **Holm p** |  |
| **Grasp force** | 56 | −0.22 [−0.46, 0.06] | .054 | .381 |  |
| **Pinch force** | 54 | −0.25 [−0.49, 0.03] | .035 | .283 |  |
| **GRASSP Strength** | 55 | −0.17 [−0.39, 0.08] | .114 | .570 |  |
| **CUE-T** | 56 | −0.06 [−0.35, 0.23] | .325 | 1.000 |  |
| **UEMS** | 56 | −0.003 [−0.25, 0.25] | .490 | 1.000 |  |
| **GRASSP Prehension Performance** | 56 | −0.02 [−0.27, 0.23] | .444 | 1.000 |  |
| **UESS** | 56 | −0.21 [−0.45, 0.05] | .059 | .381 |  |
| **GRASSP Sensibility** | 56 | 0.14 [−0.12, 0.39] | .853 | 1.000 |  |

Change was calculated as M4−M2 for ARC<sup>EX</sup> Therapy and M2−BL for rehabilitation alone. Force changes are reported in newtons and all other changes in points. Within- and between-group effects are expressed as Hedges’ *g*<sub>within</sub> and *g*<sub>between</sub>, respectively; between-group effects are Late−Early, so negative values favor Early. Continuous analyses use Spearman correlations; negative values indicate greater improvement with earlier sessions. ARC<sup>EX</sup> correlations used one-sided tests of ρ<0, whereas rehabilitation-alone correlations used two-sided tests. Pointwise two-sided 95% CIs use 10,000 participant-level bootstrap resamples. Categorical timing comparisons use Mann–Whitney tests: ARC<sup>EX</sup> tests are one-sided and rehabilitation-alone tests are two-sided. Holm correction was applied separately across eight outcomes for each analysis and phase. Continuous-analysis eligibility required a session-midpoint range <6 h and SD <2 h. E/L denotes Early/Late; bold Holm-adjusted *p* values indicate *p*<.05.

#### ARC^EX^ Therapy

Mean age was 43.8 years (SD, 14.8) in Early and 48.2 years (SD, 17.0) in Late (p=.317). The Early group had a lower proportion of men (76.0% vs 85.2%), a longer mean time since injury (6.4 vs 4.8 years), and fewer participants with AIS grade C injuries (40.0% vs 51.9%). No demographic or injury-characteristic comparison met the nominal .05 threshold (**Table 1**). Participants came from 13 sites, with no site contributing more than 28.0% of either group.

#### Rehabilitation alone

Across phases, 23 participants remained Early, 23 remained Late, and 3 remained Mixed-schedule. No participant switched directly between Early and Late; 11 were Mixed-schedule in one phase only. Outcome-specific samples ranged from 48 to 51 for rehabilitation-alone categorical analyses and from 50 to 54 for continuous analyses (**Table 2; Supplementary Table S2**).

### *Responder patterns descriptively favored Early in the ARC^EX^ phase but not the* Rehab phase

Responder proportions during the ARC^EX^ phase were descriptively higher in Early than Late across all four definitions. The Rehab phase did not show this pattern: responder proportions were similar or higher in Late (**Figure 3A**). None of the exploratory comparisons remained significant after Holm–Bonferroni correction (ARC^EX^ phase: Holm p=.248–.443; **Supplementary Table S3**). Similarly, ARC^EX^-phase nonresponders more often came from the Late group across all four definitions, although counts were small (6 to 14 per definition). This pattern was absent during the Rehab phase, in which nonresponders split more evenly between groups or were more common in Early (**Figure 3B**).

**Figure 3.**
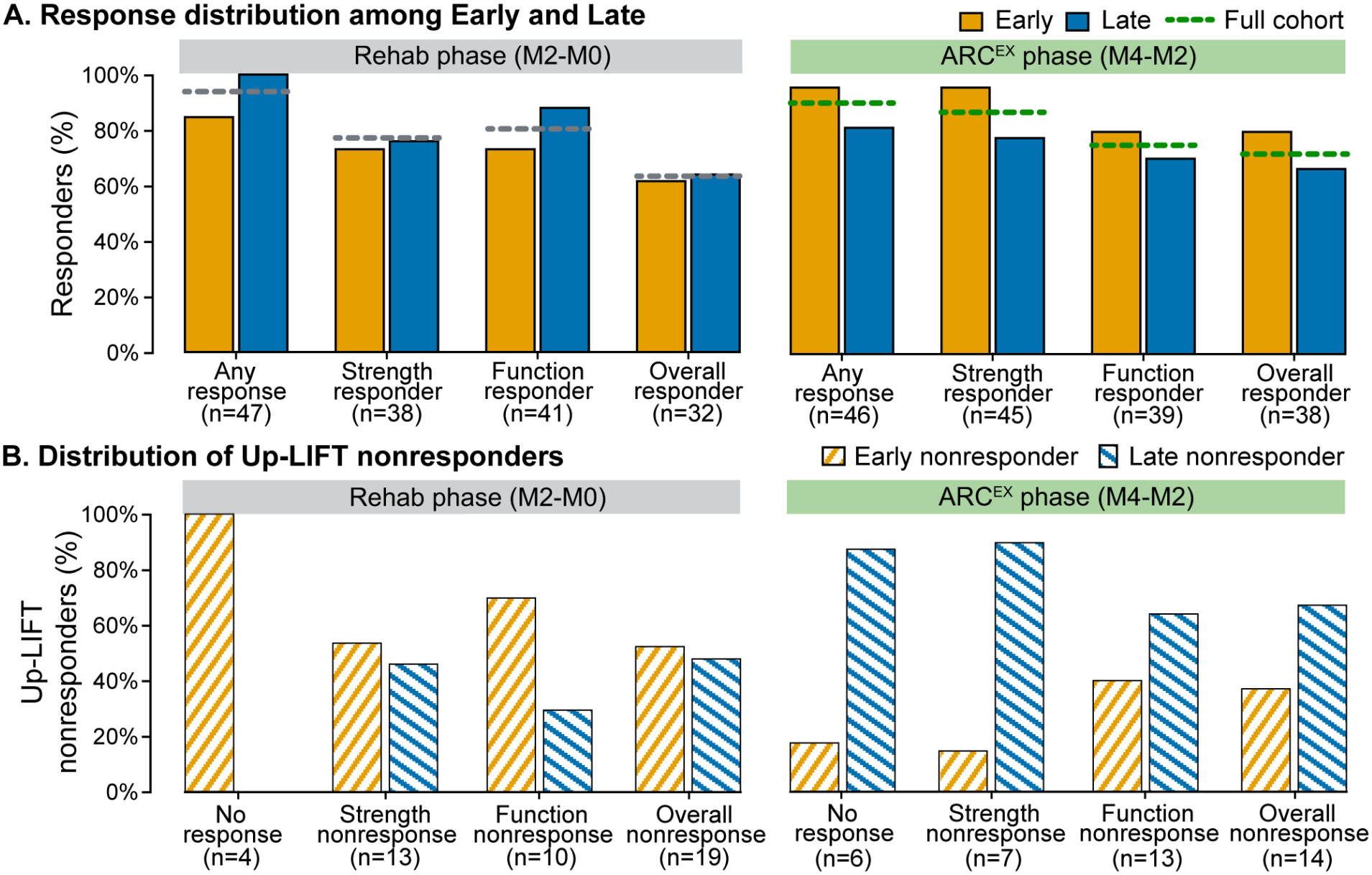
Responder and nonresponder distributions by timing group and treatment phase. (**A**) Proportions of Early and Late participants meeting the study-defined any-response, strength-response, function-response, and overall-response criteria during rehabilitation alone (M2−M0) and ARC^EX^ Therapy (M4−M2). Parenthetical *n* values indicate the total number of responders classified as Early or Late for each response definition. Dashed gray and green lines show the corresponding full-cohort response rates, including Mixed participants, during the rehabilitation and ARC^EX^ phases, respectively. (**B**) Distribution of classified nonresponders between the Early and Late groups for each response definition and phase. Each pair of bars shows the percentage of Early and Late participants among the corresponding nonresponders; parenthetical *n* values are the denominators. Mixed participants were excluded from the Early–Late distributions. Timing groups were assigned separately within each treatment phase.

### Earlier sessions corresponded to greater strength gains in the ARC^EX^ phase

During the ARC^EX^ phase, both groups improved on average across all eight outcomes, with larger mean gains in Early for every outcome. Within-group standardized changes (g_within_) ranged from 0.20 to 0.36 in Early and from <0.01 to 0.25 in Late (**Figure 4A**; **Table 2A**). All eight between-group estimates (g_between_) favored Early, with the largest differences for grasp force (g_between_=−0.74; 95% CI, −1.30 to −0.26), pinch force (g_between_=−0.68; 95% CI, −1.22 to −0.18), and GRASSP Strength (g_between_=−0.57; 95% CI, −1.07 to −0.07). Grasp and pinch force remained significant after Holm–Bonferroni correction of the one-sided tests (Holm p=.029 and .049, respectively); GRASSP Strength did not (Holm p=.164). The remaining estimates were small, ranging from −0.26 to −0.08. During the Rehab phase, between-group estimates varied in direction, ranging from −0.42 to 0.47. Neither grasp nor pinch force showed an Early advantage, although GRASSP Strength and UEMS estimates favored Early (Hedges’ g, −0.41 and −0.42), and none of the two-sided comparisons remained significant after Holm–Bonferroni correction (smallest Holm p=.348; **Figure 4B**; **Table 2B**).

**Figure 4.**
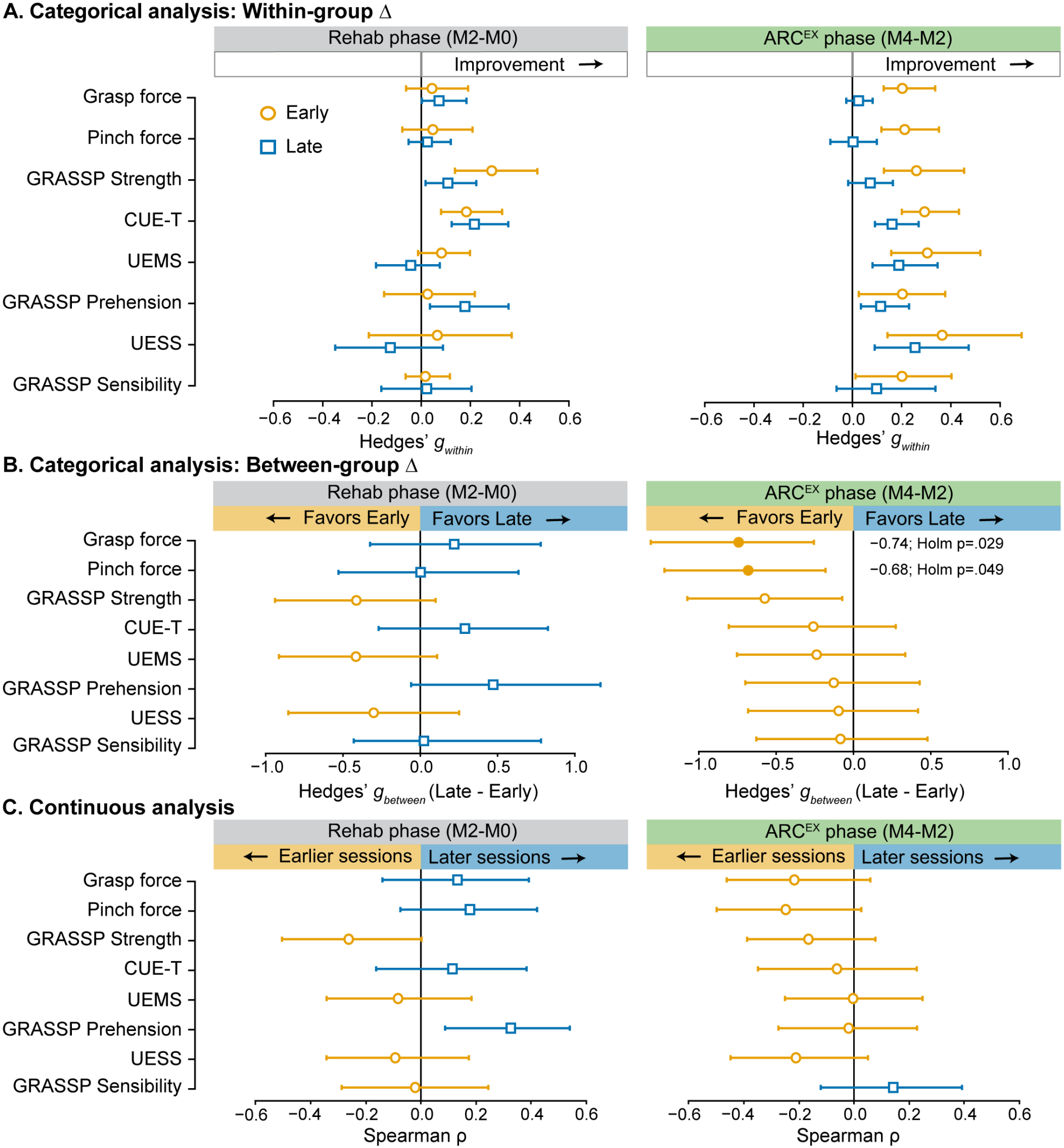
Phase-specific categorical and continuous associations between session timing and improvement. (**A**) Within-group standardized changes during rehabilitation alone (M2−M0; Rehab phase) and ARC^EX^ Therapy (M4−M2; ARC^EX^ phase). Orange circles represent Early and blue squares represent Late; positive Hedges’ *g*_within_ indicates improvement. Panel A is descriptive. (**B**) Between-group differences in change, expressed as Hedges’ *g*_between_ (Late minus Early); negative values favor Early. ARC^EX^ comparisons used one-sided Mann–Whitney tests of greater improvement in Early, whereas rehabilitation-alone comparisons were two-sided. Filled points indicate Holm-adjusted *p*<.05; adjusted *p* values are shown for ARC^EX^ grasp and pinch force. (**C**) Spearman correlations between mean session midpoint and improvement; negative values indicate greater improvement with earlier sessions. ARC^EX^ correlations used one-sided tests of ρ<0, whereas rehabilitation-alone correlations were two-sided. Holm correction was applied across the eight outcomes separately within each phase and analysis. Error bars show pointwise two-sided 95% bootstrap CIs. Timing was defined separately within each phase. CUE-T, Capabilities of Upper Extremity Test; GRASSP, Graded Redefined Assessment of Strength, Sensibility and Prehension; UEMS, Upper Extremity Motor Score; UESS, Upper-Extremity Sensory Score.

The corresponding Hodges–Lehmann estimates of the Late-minus-Early difference in ARC^EX^-phase change were −13.1 N for grasp force (95% CI, −28.3 to −2.9 N) and −9.2 N for pinch force (95% CI, −15.0 to −1.7 N), favoring Early. Both point estimates exceeded twice the corresponding minimally important differences of 6 N and 2.4 N, although both CIs included values below those thresholds. The estimate for GRASSP Strength was −2 points (95% CI, −5 to 0), whereas estimates for the remaining clinical-scale outcomes ranged from −1 to 0 points; all clinical-scale CIs included zero (**Supplementary Figure S1; Supplementary Table S3**).

### Continuous session timing showed small, nonsignificant associations

Among the 56 participants who met the ARC^EX^-phase timing-consistency criteria, seven of the eight correlations were negative, indicating that earlier sessions were associated with greater improvement. Pinch force (ρ=−0.25; 95% CI, −0.49 to 0.03; one-sided p=.035) and grasp force (ρ=−0.22; 95% CI, −0.46 to 0.06; one-sided p=.054) showed the strongest associations; UESS and GRASSP Strength showed smaller associations in the same direction, whereas GRASSP Sensibility showed a small association in the opposite direction. None remained significant after Holm–Bonferroni correction (smallest Holm p=.283). During the Rehab phase, correlations varied in direction and did not reproduce the ARC^EX^-phase pattern. Grasp and pinch force showed small associations in the opposite direction (ρ=0.13 and 0.18, respectively), and no Rehab-phase association remained significant after correction (**Figure 4C**; **Table 2C**).

### Early-favoring estimates persisted after robustness checks

Across sensitivity analyses (**Supplementary Figures S2–S7; Tables S4–S9**), estimates for grasp force, pinch force, and GRASSP Strength generally kept their Early-favoring direction and magnitude, but significance after Holm–Bonferroni correction varied, and neither force outcome remained significant in every analysis. Adjusted p values are one-sided unless noted. Individual and combined demographic and injury-characteristic adjustments produced similar estimates. In the model adjusted for all covariates, pinch force remained significant (Holm p=.039), whereas grasp force and GRASSP Strength did not (Holm p=.059 and .193). When we added each covariate separately, grasp force remained significant in four of five models (Holm p=.027–.047; age-adjusted model, Holm p=.061), whereas pinch force did not (Holm p=.053–.082). With injury level and AIS grade modeled as categorical variables, no outcome remained significant (smallest Holm p=.085). After M2 adjustment, all estimates still favored Early; grasp force remained significant (Holm p=.038), whereas pinch force and GRASSP Strength did not (Holm p=.069 and .142). Participants with greater rehabilitation-alone improvement showed less subsequent ARC^EX^ improvement in GRASSP Sensibility and Prehension Performance (two-sided Holm p=.004 and .043). Site-stratified comparisons favored Early for all outcomes, and pinch force remained significant (Holm p=.016); all estimates kept their Early-favoring direction after we omitted each site in turn. Force estimates suggested a larger Early advantage during ARC^EX^ Therapy than during rehabilitation alone, but no phase-by-timing interaction reached significance after correction (grasp force interaction, −24.2 N; 95% CI, −44.6 to −3.8 N; Holm p=.166). Grasp force, pinch force, and GRASSP Strength favored Early at every classification threshold. Grasp force remained significant at the 60%, 65%, and 70% thresholds and pinch force at 70% only. Recorded timed-session counts did not differ significantly between groups at any threshold. Finally, after we excluded extreme changes, all three estimates still favored Early, and only grasp force remained significant (Holm p=.048).

## Discussion

In this post hoc analysis, earlier ARC^EX^ sessions accompanied larger hand-force gains, but the pattern varied by outcome and analysis. All eight categorical standardized estimates favored Early, with the largest differences for grasp force, pinch force, and GRASSP Strength; grasp and pinch force remained significant after Holm–Bonferroni correction of one-sided tests. Similarly, seven of eight continuous clock-time associations pointed toward greater improvement with earlier ARC^EX^ sessions, although none reached significance after correction. For grasp force, pinch force, and GRASSP Strength, effect directions remained stable across sensitivity analyses that accounted for demographic and injury characteristics, M2 values, site, classification thresholds, and extreme changes, although statistical significance varied. Two measured imbalances do not appear to explain the Early advantage: Late participants had a shorter mean time since injury (4.8 vs 6.4 years) and a higher proportion of AIS grade C injuries (52% vs 40%), the subgroup that responded best in Up-LIFT.^2^ However, the trial did not randomize session timing, so unmeasured differences between schedules could still explain these findings.

During the ARC^EX^ phase, earlier sessions accompanied larger pinch and grasp force gains, whereas these outcomes showed no Early advantage during the Rehab phase. GRASSP Strength, by contrast, showed an Early-favoring estimate in both phases, so its association may not be specific to stimulation. Among adults without SCI, maximal voluntary strength commonly increases later in the day.^26,27^ The force findings during ARC^EX^ Therapy therefore run counter to that typical daily pattern, although this comparison remains indirect because our outcomes reflect accumulated therapeutic change rather than within-day performance. The formal phase interaction was inconclusive, so these data do not show that timing effects differed between phases. If prospective studies confirm this phase-specific pattern, it may indicate that pathways or physiological constraints distinct from those influencing rehabilitation alone or isolated force production shape stimulation-enabled rehabilitation. The concentration of the association in force outcomes may also partly reflect a greater sensitivity to small changes than broader functional assessments. The findings do not establish that earlier-day ARC^EX^ Therapy is superior, provide clinical treatment guidelines, or imply that clinicians should avoid later-day therapy; meaningful responses occurred across treatment schedules. These patterns support prospective testing of session timing, a modifiable feature of ARC^EX^ delivery.

### Candidate mechanisms

Adenosine offers one plausible mechanism for the timing association. In cats and rats, basal forebrain extracellular adenosine approximately doubled between the second and sixth hours of wakefulness, reaching approximately four times the pre-deprivation baseline by hour 6 in rats.^12,28^ Although the trial did not measure participants’ wake times or adenosine levels, Early participants may have begun each session with lower adenosine tone than Late participants. Through A1 receptors, adenosine suppresses excitatory synaptic transmission and raises the threshold for neural firing;^29,30^ lower tone at session start could leave more dynamic range for stimulation to drive repeated activation of residual spinal sensorimotor circuits. Electrical stimulation can increase extracellular adenosine in central nervous system preparations,^31^ and adenosine receptor modulation has modified responses to epidural spinal stimulation in rats^16^ and to transcutaneous electrical nerve stimulation (TENS) in humans.^32^ Higher adenosine tone during later sessions could therefore constrain spinal network recruitment during ARC^EX^ Therapy and, across repeated sessions, limit cumulative force gains. Acute intermittent hypoxia models provide further evidence that daily variation in spinal adenosine can alter the mechanism of spinal motor plasticity, not only its magnitude.^14^

However, these studies used different preparations or stimulation modalities, and we did not measure central adenosine, time awake, sleep, or chronotype. This study therefore cannot determine whether transcutaneous spinal stimulation increased central adenosine concentrations or whether adenosine mediated the observed timing associations.

Other mechanisms could also contribute. Cortisol,^33^ melatonin,^34^ BDNF,^35^ body temperature,^36^ prior activity,^37^ and other excitatory and inhibitory processes vary across the day and may influence rehabilitation or neuromodulation in different, and sometimes opposing, directions.^9^ Our data do not identify a causal pathway.

Scheduling-linked factors could also explain the associations because they may influence both when participants attended sessions and how much they improved. In cervical SCI, these factors include lengthy morning self-care routines, caregiver and transportation dependence,^38^ anti-spasticity medication timing,^39^ sleep-disordered breathing and daytime sleepiness,^40^ orthostatic symptoms,^41^ and morning caffeine intake.^18^ Because caffeine antagonizes adenosine receptors, morning use could also complicate an adenosine interpretation.

### Clinical implications and prospective tests

If a reproducible therapeutic window exists, timing could become an important dimension of neuromodulation dose, alongside stimulation amplitude and cumulative duration.

Prospective studies should test these possibilities before clinicians adopt them. A prospective trial should randomize treatment windows, standardize assessment timing, stratify or measure chronotype, and control caffeine exposure. While direct measurements of central adenosine are too invasive, within-day measures of spinal excitability, cortisol, sleep–wake patterns, caffeine, and medication would distinguish clock time from biological time. A factorial later-day intervention with placebo, caffeine, or a selective adenosine-receptor antagonist could then test whether timing is predictive, causal, or pharmacologically modifiable.

### Limitations

Several limitations constrain interpretation. The parent trial did not randomize treatment timing, so Early and Late schedules may reflect site practices, transportation, employment, caregiver availability, injury characteristics, baseline performance, medication schedules, or other determinants of recovery. Because the trial did not record wake time, chronotype, sleep, or caffeine exposure, session clock time could not indicate each participant’s circadian phase or how long they had been awake. The median cutoff reflected clinic scheduling rather than biology, and our classification rules excluded 8 participants from categorical and 4 from continuous analyses; these rules reduced exposure misclassification but introduced sensitivity to threshold choice and potential selection bias. Sample sizes were modest, and we explored multiple outcomes. Demographic adjustment and site-based analyses addressed measured sources of confounding, but the modest sample limited model complexity, precision, and control of residual confounding. Assessors were not blinded to treatment timing; however, the timing hypothesis arose after data collection, so assessors could not have scored outcomes in its favor. The trial did not record assessment clock times; if participants completed assessments near their usual session times, change scores would largely cancel time-of-day effects on strength measurement.^26^ We did not measure adenosine or other candidate mediators (e.g., cortisol). Finally, rehabilitation always preceded ARC^EX^ Therapy, so we cannot attribute phase-specific differences to stimulation alone; they may also reflect treatment order, accumulated practice, or changing recovery trajectories. Given the post hoc design and modest sample size, we consider the overall pattern hypothesis-generating.

## Conclusions

Treatment timing may represent an overlooked temporal dimension of neuromodulation dose, but these findings do not support a universal morning-treatment rule. The consistent direction across responder distributions and categorical and continuous analyses identifies timing as a plausible, testable source of response variability, while the pattern in grasp and pinch force, which the phase interaction did not confirm, raises the possibility that its influence depends on the stimulation context. Adequately powered randomized studies should confirm this association, determine whether a therapeutic window exists, and establish whether time-varying biological pathways can predict or modify treatment response.

## Acknowledgements

We thank the Up-LIFT participants for their time and commitment, and the site investigators, therapists, and research staff for delivering the trial and recording the session data that made this analysis possible.

## Author contributions

NN: Conceptualization, Formal analysis, Methodology, Visualization, Writing – original draft, Writing – review & editing; KG: Data curation, Formal analysis, Project administration, Writing – review & editing; JS: Data curation, Formal analysis, Writing – review & editing; GS: Validation, Writing – review & editing; RT: Conceptualization, Formal analysis, Methodology, Visualization, Funding acquisition, Project administration, Supervision, Validation, Writing – review & editing.

## Ethical Considerations

The parent trial investigators conducted the study in accordance with the Declaration of Helsinki and Good Clinical Practice guidelines. The institutional review board or ethics committee at each participating site approved the protocol, with central oversight by the Advarra Institutional Review Board (Pro00046320). For this secondary (post hoc) analysis of previously collected de-identified data from the Up-LIFT trial (NCT04697472), the Mass General Brigham Institutional Review Board determined that the project qualified for exemption (2026P003098).

## Consent to participate

All participants provided written informed consent for enrollment in the parent trial. The present analysis used de-identified data, and we conducted all analyses using participant study codes without access to directly identifiable information.

## Consent for publication

Not applicable. This manuscript reports a secondary analysis of de-identified data and contains no individual participant identifiable information, images, or videos.

## Use of artificial intelligence (AI)

The authors used CoPilot (version: 158.0.4370.33) to edit the manuscript for organization and to review the text for internal consistency against the tables and reporting guidelines. The authors reviewed and verified the scientific content, analyses, interpretation, and references and retain full responsibility for the manuscript.

## Data availability

The data supporting this study’s findings are not publicly available because restrictions govern the use of clinical trial data. Qualified researchers may request access from ONWARD Medical, subject to a data use agreement. The supplementary methods, tables, and figures cited in the text are available from the corresponding author on request.

## References

1. Anderson KD. Targeting recovery: priorities of the spinal cord-injured population. J Neurotrauma. Oct 2004;21(10):1371–83. doi:10.1089/neu.2004.21.1371

2. Moritz C, Field-Fote EC, Tefertiller C, et al. Non-invasive spinal cord electrical stimulation for arm and hand function in chronic tetraplegia: a safety and efficacy trial. Nat Med. May 2024;30(5):1276–1283. doi:10.1038/s41591-024-02940-9

3. U.S. Food and Drug Administration. Device classification under section 513 (f)(2)(De Novo). 2024. https://www.accessdata.fda.gov/scripts/cdrh/cfdocs/cfpmn/denovo.cfm

4. Gelenitis K, Santamaria A, Pradarelli J, et al. Non-invasive Transcutaneous Spinal Cord Stimulation Programming Recommendations for the Treatment of Upper Extremity Impairment in Tetraplegia. Neuromodulation. Jan 2025;28(1):162–173. doi:10.1016/j.neurom.2024.05.005

5. Hernandez-Navarro A, Ros-Alsina A, Yurtseven M, Wright M, Kumru H. Non-invasive cerebral and spinal cord stimulation for motor and gait recovery in incomplete spinal cord injury: systematic review and meta-analysis. J Neuroeng Rehabil. Mar 7 2025;22(1):53. doi:10.1186/s12984-025-01557-4

6. Megia Garcia A, Serrano-Munoz D, Taylor J, Avendano-Coy J, Gomez-Soriano J. Transcutaneous Spinal Cord Stimulation and Motor Rehabilitation in Spinal Cord Injury: A Systematic Review. Neurorehabil Neural Repair. Jan 2020;34(1):3–12. doi:10.1177/1545968319893298

7. Frank MG. Circadian Regulation of Synaptic Plasticity. Biology (Basel). Jul 13 2016;5(3)doi:10.3390/biology5030031

8. Ly JQM, Gaggioni G, Chellappa SL, et al. Circadian regulation of human cortical excitability. Nat Commun. Jun 24 2016;7:11828. doi:10.1038/ncomms11828

9. Sale MV, Ridding MC, Nordstrom MA. Circadian modulation of neuroplasticity in humans and potential therapeutic implications. Rev Neurosci. 2010;21(1):55–66. doi:10.1515/revneuro.2010.21.1.55

10. Chmiel J, Malinowska A. The Influence of Circadian Rhythms on Transcranial Direct Current Stimulation (tDCS) Effects: Theoretical and Practical Considerations. Cells. Jul 25 2025;14(15)doi:10.3390/cells14151152

11. Basheer R, Strecker RE, Thakkar MM, McCarley RW. Adenosine and sleep-wake regulation. Prog Neurobiol. Aug 2004;73(6):379–96. doi:10.1016/j.pneurobio.2004.06.004

12. Porkka-Heiskanen T, Strecker RE, Thakkar M, Bjorkum AA, Greene RW, McCarley RW. Adenosine: A Mediator of the Sleep-Inducing Effects of Prolonged Wakefulness. Science. May 23 1997;276(5316):1265–1268.

13. Liu DK, Horner RL, Wojtowicz JM. Time of day determines modulation of synaptic transmission by adenosine in the rat hippocampal slices. Neurosci Lett. Mar 24 2000;282(3):200–2. doi:10.1016/s0304-3940(00)00881-8

14. Marciante AB, Seven YB, Kelly MN, Perim RR, Mitchell GS. Magnitude and Mechanism of Phrenic Long-term Facilitation Shift Between Daily Rest Versus Active Phase. Function (Oxf). 2023;4(6):zqad041. doi:10.1093/function/zqad041

15. Taccola G, Olivieri D, D’Angelo G, Blackburn P, Secchia L, Ballanyi K. A(1) adenosine receptor modulation of chemically and electrically evoked lumbar locomotor network activity in isolated newborn rat spinal cords. Neuroscience. Oct 11 2012;222:191–204. doi:10.1016/j.neuroscience.2012.07.030

16. Taccola G, Salazar BH, Apicella R, Hogan MK, Horner PJ, Sayenko D. Selective Antagonism of A1 Adenosinergic Receptors Strengthens the Neuromodulation of the Sensorimotor Network During Epidural Spinal Stimulation. Front Syst Neurosci. 2020;14:44. doi:10.3389/fnsys.2020.00044

17. Navarrete-Opazo A, Dougherty BJ, Mitchell GS. Enhanced recovery of breathing capacity from combined adenosine 2A receptor inhibition and daily acute intermittent hypoxia after chronic cervical spinal injury. Exp Neurol. Jan 2017;287(Pt 2):93–101. doi:10.1016/j.expneurol.2016.03.026

18. Trumbower RD, Barth S, Tuthill C, et al. Caffeine Enhances Intermittent Hypoxia-Induced Gains in Walking Function for People with Chronic Spinal Cord Injury. J Neurotrauma. Dec 2022;39(23-24):1756–1763. doi:10.1089/neu.2022.0120

19. Fredholm BB, Battig K, Holmen J, Nehlig A, Zvartau EE. Actions of caffeine in the brain with special reference to factors that contribute to its widespread use. Pharmacol Rev. Mar 1999;51(1):83–133.

20. von Elm E, Altman DG, Egger M, et al. The Strengthening the Reporting of Observational Studies in Epidemiology (STROBE) statement: guidelines for reporting observational studies. Epidemiology. Nov 2007;18(6):800–4. doi:10.1097/EDE.0b013e3181577654

21. Smaby N, Johanson ME, Baker B, Kenney DE, Murray WM, Hentz VR. Identification of key pinch forces required to complete functional tasks. J Rehabil Res Dev. Mar 2004;41(2):215–24. doi:10.1682/jrrd.2004.02.0215

22. Kirshblum SC, Waring W, Biering-Sorensen F, et al. Reference for the 2011 revision of the International Standards for Neurological Classification of Spinal Cord Injury. J Spinal Cord Med. Nov 2011;34(6):547–54. doi:10.1179/107902611X13186000420242

23. Marino RJ, Kern SB, Leiby B, Schmidt-Read M, Mulcahey MJ. Reliability and validity of the capabilities of upper extremity test (CUE-T) in subjects with chronic spinal cord injury. J Spinal Cord Med. Jul 2015;38(4):498–504. doi:10.1179/2045772314Y.0000000272

24. Kalsi-Ryan S, Beaton D, Curt A, et al. The Graded Redefined Assessment of Strength Sensibility and Prehension: reliability and validity. J Neurotrauma. Mar 20 2012;29(5):905–14. doi:10.1089/neu.2010.1504

25. Holm S. A simple sequentially rejective multiple test procedure. Scandinavian Journal of Statistics. 1979;6(2):65–70.

26. Douglas CM, Hesketh SJ, Esser KA. Time of Day and Muscle Strength: A Circadian Output? Physiology (Bethesda). Jan 1 2021;36(1):44–51. doi:10.1152/physiol.00030.2020

27. Gauthier A, Davenne D, Martin A, Van Hoecke J. Time of day effects on isometric and isokinetic torque developed during elbow flexion in humans. Eur J Appl Physiol. Mar 2001;84(3):249–52. doi:10.1007/s004210170014

28. Kalinchuk AV, McCarley RW, Porkka-Heiskanen T, Basheer R. The time course of adenosine, nitric oxide (NO) and inducible NO synthase changes in the brain with sleep loss and their role in the non-rapid eye movement sleep homeostatic cascade. J Neurochem. Jan 2011;116(2):260–72. doi:10.1111/j.1471-4159.2010.07100.x

29. Dunwiddie TV, Masino SA. The role and regulation of adenosine in the central nervous system. Annu Rev Neurosci. 2001;24:31–55. doi:10.1146/annurev.neuro.24.1.31

30. Witts EC, Nascimento F, Miles GB. Adenosine-mediated modulation of ventral horn interneurons and spinal motoneurons in neonatal mice. J Neurophysiol. Oct 2015;114(4):2305–15. doi:10.1152/jn.00574.2014

31. Lloyd HG, Lindstrom K, Fredholm BB. Intracellular formation and release of adenosine from rat hippocampal slices evoked by electrical stimulation or energy depletion. Neurochem Int. Aug 1993;23(2):173–85. doi:10.1016/0197-0186(93)90095-m

32. Marchand S, Li J, Charest J. Effects of caffeine on analgesia from transcutaneous electrical nerve stimulation. N Engl J Med. Aug 3 1995;333(5):325–6. doi:10.1056/NEJM199508033330521

33. Sale MV, Ridding MC, Nordstrom MA. Factors influencing the magnitude and reproducibility of corticomotor excitability changes induced by paired associative stimulation. Exp Brain Res. Aug 2007;181(4):615–26. doi:10.1007/s00221-007-0960-x

34. Thofner Hulten VD, Biering-Sorensen F, Jorgensen NR, Jennum PJ. Melatonin and cortisol in individuals with spinal cord injury. Sleep Med. Nov 2018;51:92–98. doi:10.1016/j.sleep.2018.07.008

35. Begliuomini S, Lenzi E, Ninni F, et al. Plasma brain-derived neurotrophic factor daily variations in men: correlation with cortisol circadian rhythm. J Endocrinol. May 2008;197(2):429–35. doi:10.1677/joe-07-0376

36. Atkinson G, Reilly T. Circadian variation in sports performance. Sports Med. Apr 1996;21(4):292–312. doi:10.2165/00007256-199621040-00005

37. Hand BJ, Opie GM, Sidhu SK, Semmler JG. Motor cortex plasticity is greater in endurance-trained cyclists following acute exercise. J Appl Physiol (1985). Oct 1 2022;133(4):932–944. doi:10.1152/japplphysiol.00213.2022

38. Smith EM, Boucher N, Miller WC. Caregiving services in spinal cord injury: a systematic review of the literature. Spinal Cord. Aug 2016;54(8):562–9. doi:10.1038/sc.2016.8

39. de Sousa N, Santos D, Monteiro S, Silva N, Barreiro-Iglesias A, Salgado AJ. Role of Baclofen in Modulating Spasticity and Neuroprotection in Spinal Cord Injury. J Neurotrauma. Feb 2022;39(3-4):249–258. doi:10.1089/neu.2020.7591

40. Graco M, McDonald L, Green SE, Jackson ML, Berlowitz DJ. Prevalence of sleep-disordered breathing in people with tetraplegia-a systematic review and meta-analysis. Spinal Cord. May 2021;59(5):474–484. doi:10.1038/s41393-020-00595-0

41. Krassioukov A, Eng JJ, Warburton DE, Teasell R. A systematic review of the management of orthostatic hypotension after spinal cord injury. Arch Phys Med Rehabil. May 2009;90(5):876–85. doi:10.1016/j.apmr.2009.01.009

